# Evaluating gaps in biobanking consent and specimen collection in gynecologic cancer research

**DOI:** 10.64898/2026.12.16.26370684

**Authors:** Hiruni K. Sumanasiri-Smith, Donna A. Santillan, Kaitriana E. Colling, Andrew Twombley, Abigail M. Morrison, Meghan Funk, Sofia Gabrilovich, Stephanie J.T. Chen, Alison Greteman, Kristen L. Coleman, Kristina W. Thiel

**Affiliations:** 1 Department of Obstetrics and Gynecology, University of Iowa, Iowa City, Iowa, USA; 2 Holden Comprehensive Cancer Center, University of Iowa, Iowa City, Iowa, USA; 3 Medical College of Wisconsin, Milwaukee, Wisconsin, USA; 4 Department of Pathology, University of Iowa, Iowa City, Iowa USA

## Abstract

**Introduction:** Biobanking of patient-derived tumor specimens is essential for advancing translational research in gynecologic cancers. Differences in patient consenting and tissue acquisition limits development of representative disease models.

**Methods:** This retrospective study assessed current biobanking practices by evaluating patient consent and tumor collection rates among individuals undergoing surgery for suspected ovarian and uterine cancer at a single institution over an 18-month period. Demographic and clinical characteristics, consent setting, consent outcomes, and tumor procurement outcomes were analyzed to identify associations with research participation and biospecimen acquisition.

**Results:** Among 517 prescreened eligible patients, 460 (89.0%) were approached for consent and 428 (93.0% approached) consented to participate in research. Consent rates differed significantly by consent setting, with the highest rates observed in pre-surgical settings and the lowest with post-collection consent. Lower consent rates were observed among patients aged ≥80 years and differed by race/ethnicity but not rurality. Tumor specimens were successfully collected from 257 patients (55.9% of approached). Specimen acquisition was primarily limited by operational and clinical factors, including pathology prioritization and insufficient residual tissue availability. Tumor collection rates did not differ by cancer type.

**Conclusions:** Gynecologic oncology patients demonstrated a high willingness to participate in biobanking. A substantial gap existed between patient consent and successful specimen acquisition, driven largely by operational and clinical barriers. Evaluating consent and specimen acquisition workflows can help identify barriers to biospecimen availability and representative participation. These findings provide a foundation for future quality improvements leading to better research coordination, streamline procurement, and reduce specimen loss.

## Introduction

Biobanking of patient tumor specimens is a major cornerstone of translational research in oncology. The availability of clinically annotated high-quality biospecimens allows researchers to develop relevant disease models, identify biomarkers of response, and discover new therapeutic options.

The value of biobanking goes beyond assisting in molecular discovery; biobanks help support for clinical trials and research into the biological, clinical, and social factors that contribute to differences in cancer outcomes across populations. Recent studies have demonstrated persistent disparities in cancer incidence, treatment, and survival among rural and racial/ethnic populations in the United States and other developed countries^1^. Therefore, there is a critical need for participation in biobanking biological specimens across all demographics^2, 3^. Disproportionate inclusion of demographic groups can skew data sets, reduce the generalizability of the research findings, and impede patients from receiving effective cancer treatments based on their unique characteristics^4, 5^.

Gynecologic malignancies represent a substantial public health burden^6^, and the number of novel therapeutic strategies based on molecular signatures have lagged behind other more common cancer types such as lung and breast cancer. This discrepancy is driven in large part by a paucity of preclinical models that reflect the disease spectrum in different patient populations. Indeed, the two most common gynecologic malignancies in developed countries, ovarian and uterine (primarily endometrial) cancer, are characterized by multiple histologic subtypes, genetic heterogeneity, and variable treatment responses^7, 8^. However, large publicly available gynecologic tumor data sets contain primarily the most common histologic types and have a disproportionately lower number of cases from racial/ethnic minority groups and of less common histologic subtypes ^9, 10^. This is a major roadblock in cancer research because Black women with endometrial or ovarian cancer have increased mortality as compared to other racial/ethnic groups, are more frequently diagnosed at advanced stages, and are more likely to receive non-standard care ^8, 11^. In addition, standard-of-care treatments are often less effective for rare histologic subtypes, further emphasizing the need for representative preclinical models. Expanding biobanking efforts to include biospecimens from all patients with suspected gynecologic malignancies may help address these limitations and improve the development of more representative disease models^12, 13^.

At many academic medical centers, centralized tissue procurement programs help coordinate patient consent and specimen acquisition for research^14^. In oncology, these programs typically work alongside surgical and pathology teams to identify eligible patients and collect residual tissue during or after diagnostic evaluation. Patients may be approached for research participation in several clinical settings, including pre-operative clinic visits, pre-operative waiting area, inpatient post-operative units, or through post-collection consent obtained by mail or during follow-up clinic visits. Despite these coordinated systems and multiple opportunities to obtain consent, several barriers may limit successful specimen collection, such as lack of patient engagement in research (e.g., decline consent or language barriers during the consent process), logistical delays during specimen processing, limited staffing availability for patient consenting or specimen collection, and insufficient residual material^15, 16^.

Systematic evaluation of consent and specimen acquisition workflows can identify gaps between patients’ eligibility, research participation, and specimen availability, informing future quality improvement efforts in biobanking. Monitoring these areas can distinguish barriers to obtaining consent from clinical and operational constraints on tissue procurement and identify opportunities for targeted workflow improvement.

The objective of this study was to evaluate rates of patient consent and tumor specimen collection among gynecologic oncology patients at a single academic institution over an 18-month period. Specifically, we sought to examine how demographic characteristics, consent settings, and operational barriers influence consent outcomes and specimen acquisition. By systematically characterizing these patterns, this study assesses current biobanking practices to identify gaps in participation and specimen collection to inform future strategies for improving efficiency and representativeness of gynecologic cancer biobanking.

## Materials and Methods

### Ethics statement

All procedures that involve human participants and biological specimens were conducted in accordance with the ethical standards of the University of Iowa Institutional Review Board (IRB protocols #201708847-PERCH Unified Biorepository Consent and #201809807, GynOnc Bank), and the principles outlined in the Declaration of Helsinki and its subsequent revisions. Written informed consent was obtained from patients for biobank enrollment. The research team was granted IRB approved access to patient records through the electronic medical record system (EPIC) for the purpose of clinical data abstraction. Biological specimens and clinical information were collected and managed under the oversight of the University of Iowa Tissue Procurement Core (TPC).

### Study cohort

This study evaluated patients receiving care in a gynecologic oncology setting in which patients were approached for research participation between July 2023 to December 2024 at the Holden Comprehensive Cancer Center at University of Iowa Health Care, which serves both urban and rural populations across the upper Midwest region. Inclusion criteria included patients ≥18 years of age undergoing surgery for suspected ovarian or uterine malignancy based on pre-operative findings, including imaging studies, serum tumor markers (e.g., CA-125), and histopathologic evaluation when available. Clinical diagnosis and patient demographics were extracted from the electronic medical record (EPIC, Verona, WI). Demographic information (race, ethnicity, primary spoken language, ZIP code) was self-reported by patients. Rurality was assessed using Rural-Urban Commuting Area (RUCA) codes based on patient ZIP codes and categorized as urban (RUCA 1-3) or rural (RUCA 4-10). Final diagnoses were based on post-operative histopathologic evaluation and categorized as benign/pre-malignant, ovarian cancer subtypes, endometrial/uterine cancer subtypes, and other malignancies.

### Specimen acquisition and biobanking

Patient consent was obtained by trained staff using standardized protocols. Consent was obtained in one of four clinical settings: 1) pre-operative outpatient clinic visit; 2) Day of Surgery Admissions (the pre-operative waiting area); 3) post-operative inpatient units (prior to discharge); and 4) after discharge through follow-up clinic visits or mailed consent forms within 90 days of specimen collection. Data were also collected for consent status, setting of consent and tissue availability, as well as explanations for specimens that were not collected. Reasons for unsuccessful specimen procurement were categorized based on clinical and operational documentation and were binned into the following categories: pathology prioritization, insufficient residual tumor volume, lack of consent, surgery cancellation, after standard business hours collection limitations, and other logistical factors.

Specimen acquisition from patients occurred as follows: first, specimens were transferred from the operating room to the gross pathology laboratory for initial gross examination. Trained pathology faculty/staff dissected a representative portion of tumor that was not necessary for histopathology and final diagnosis and transferred specimens to trained tissue procurement staff for subsequent cryopreservation and storage. Specimens were transferred to tissue procurement personnel within approximately 30 minutes to 2 hours following surgical resection to preserve tissue viability. When possible, an uninvolved region of the corresponding organ site of cancer was also obtained and cryopreserved to provide a paired uninvolved tissue sample. Specimens were stored in the tissue procurement facility and made available to researchers in a coded manner after consent was obtained. If written consent was not obtained within 90 days of specimen collection, biological specimens were destroyed in accordance with IRB protocol.

### Statistical analysis

Statistical analyses were performed using GraphPad Prism version 11.0.0. Patient demographic, clinical, consent, and tumor collection characteristics were summarized using descriptive statistics and reported as frequencies and percentages.

Based on observations from clinical tissue procurement workflows and prior literature, a series of *a priori* hypotheses were developed to evaluate factors associated with patient consent and tumor acquisition. The primary outcomes of interest were consenting status (consented versus declined) and tumor collection status (collected versus not collected).

For consent analysis, only patients who were approached for participation (*N* = 460) were included. Associations between consent status and categorical patient characteristics, including consent setting, age group, race/ethnicity, rurality, suspected cancer type, and malignancy category (gynecologic versus other site of origin), were evaluated using contingency table analyses with two-sided chi-square tests. Chi-square tests were selected because the variables of interest were categorical, and sample sizes were sufficient to support contingency table analysis. Age was analyzed using predefined categories (<40 versus ≥40 years and <80 versus ≥80 years). Race/ethnicity analyses compared White non-Hispanic patients with all other racial and ethnic groups combined because of limited sample sizes within individual racial and ethnic minority groups.

For tumor collection analyses, all prescreened eligible patients (*N* = 517) were included. Associations between tumor collection status and cancer type were evaluated using contingency table analyses with two-sided chi-square tests.

All statistical tests were two-sided with an alpha = 0.05.

## Results

### Characteristics of the study population

Between July 2023 and December 2024, a total of 517 patients were prescreened for participation in gynecologic cancer biobanking (**Figure 1**).

**Figure 1:**
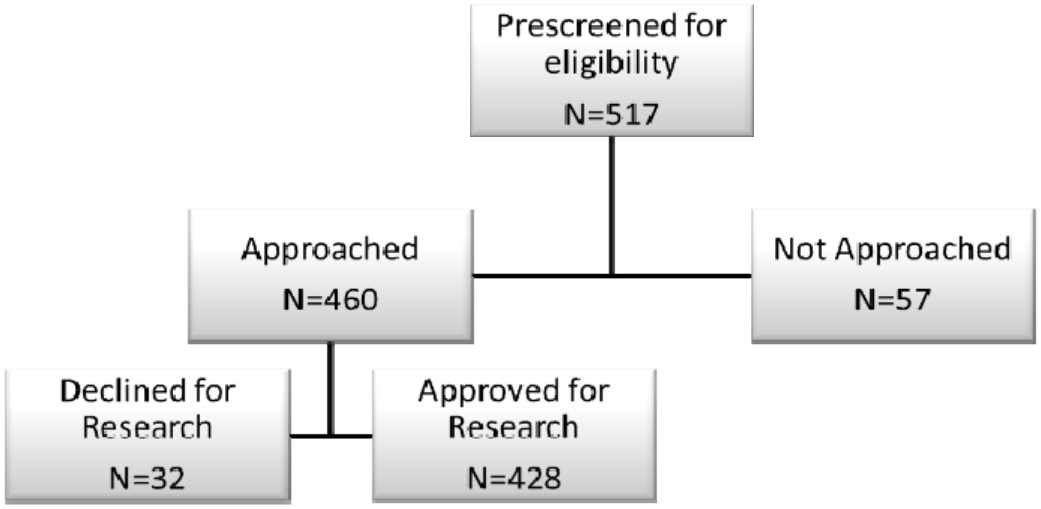
Schema for patient prescreening and consent for research participation. Between July 2023 to December 2024, 517 patients were prescreened for eligibility to participate in gynecological cancer biological specimen donation for research. Of these 517 patients, 460 patients were approached for consent. 57 patients were not approached due to clinical or logical constraints. Among the approached patients, 428 provided consent for research, while 32 declined, for a consent rate of 93.0% of approached patients.

Demographics and clinical characteristics of the prescreened population are summarized in **Table 1**. The mean age of participants was 62.7 years (range: 21-90 years). Consistent with the demographic distribution for the study center, the cohort was predominantly White, non-Hispanic (92.84%), with limited representation of Hispanic or Latino (2.32%), African American or Black (2.32%), Asian (0.58%), American Indian or Alaskan Native (0.39%), and other racial/ethnic groups. The majority of patients self-reported English as their primary language (99.42%), with very few reporting Marshallese, Korean, or Spanish. Rural-Urban Commuting Area (RUCA) classification indicated that 310 (59.96%) patients resided in urban areas (RUCA 1-3), while 207 (40.04%) lived in rural areas (RUCA 4-10), in line with the rural/urban distribution in the State of Iowa^17^.

Based on histopathologic review, 130 patients (25.14%) were diagnosed with benign or pre-malignant conditions, 72 (13.93%) with ovarian cancer of any histology, and 309 (59.77%) with uterine cancer. Among ovarian cancers, high-grade serous carcinoma was the most common histologic subtype (*n* = 51, 70.83%), while low grade (FIGO grades 1 and 2) endometrioid endometrial carcinoma was most common among uterine cancers (*n* = 258, 83.49%).

**Table 1:** Demographic and clinical characteristics of prescreened study population (N=517). Race, ethnicity, language and zip codes were all self-reported and recorded according to categories provided in and extracted from the medical record. Rurality was determined using the Rural-Urban Commuting Area (RUCA) Code based on self-reported ZIP code as follows: urban= 1-3; rural= 4-10. Final Diagnosis was based on post-operative histopathology and categorized as benign/pre-malignant, ovarian cancer subtypes, endometrial/uterine cancer subtypes, and other malignancies.

| **Age (average, range)** | 62.7 (21-90) |
|---|---|
| **Race/Ethnicity** (N = 517) |  |
| White, non-Hispanic | 480 (92.84%) |
| Hispanic or Latino of any race | 12 (2.32%) |
| African American or Black, non-Hispanic | 12 (2.32%) |
| Asian | 3 (0.58%) |
| American Indian or Alaskan Native | 2 (0.39%) |
| Native Hawaiian or Pacific Islander | 1 (0.19%) |
| 2+ more races | 1 (0.19%) |
| Declined to answer | 6 (1.16%) |
| **Language** (N = 517) |  |
| English | 514 (99.42%) |
| Marshallese | 1 (0.19%) |
| Korean | 1 (0.19%) |
| Spanish | 1 (0.19%) |
| **RUCA Code** (N = 517) |  |
| 1-3 (Urban) | 310 (59.96%) |
| 4-10 (Rural) | 207 (40.04%) |
| **Diagnosis** (N = 517) |  |
| Benign/pre-malignant | 130 (25.14%) |
| Ovarian | 59 |
| Uterine | 71 |
| Ovarian | 72 (13.93%) |
| Benign/pre-malignant ovarian lesion |  |
| High-grade serous carcinoma | 51 |
| Low-grade serous carcinoma | 7 |
| Clear cell carcinoma | 3 |
| Mucinous carcinoma | 4 |
| Granulosa cell carcinoma | 1 |
| Other ovarian malignancy | 6 |
| Uterine | 309 (59.77%) |
| Benign/pre-malignant uterine lesion |  |
| Low-grade endometrioid carcinoma | 258 |
| High-grade endometrioid carcinoma | 23 |
| Serous carcinoma | 12 |
| Clear cell carcinoma | 5 |
| Carcinosarcoma carcinoma | 8 |
| Other uterine malignancy | 3 |
| Mullerian cancer | 2 (0.39%) |
| Peritoneal cancer | 2 (0.39%) |
| Thyroid cancer (ovarian origin) | 1 (0.19%) |
| Sarcoma (non-gynecologic origin) | 1 (0.19%) |

### Consent approval rates differed by the setting of consent and age

To identify workflow gaps that can be targets for areas of future quality improvement, we evaluated the progression from patient prescreening to consent and tumor specimen availability. Of the 517 prescreened eligible patients, 460 (88.97%) were approached for consent, while 57 (11.02%) were not approached due to operational, clinical, diagnostic, or logistical barriers. These included procedures occurring outside Tissue Procurement Core staffing hours (*n* = 9), language barriers during the consent process (*n* = 2), patient factors affecting capacity to consent (*n* = 2), and cases in which all available tissue was required for diagnostic evaluation (*n* = 44) (**Figure 1**). Note that, for the latter, consent would have been attempted in the post-consent setting if tissue was obtained. Among the approached patients, 428 consented to research participation (denoted as “Approved for Research”) and 32 declined (denoted as “Declined for Research”), for a consent rate of 93.04%.

Consent outcomes by setting and demographic subgroup are shown in **Table 2**. Patient consenting primarily occurred in the pre-operative waiting area (*n* = 364), followed by pre-operative clinic visits (*n* = 36), inpatient post-operative settings (*n* = 26) and after discharge, either by mail or at a post-operative clinic visit (*n* = 34). Per the IRB protocol, consent must obtained within 90 days of specimen procurement; specimens are destroyed if consent is not obtained. Consent rates were highest in the pre-surgical setting as compared to all other consent settings (p<0.0001). Decline rates were highest after discharge (34.48%) and lowest in the pre-operative clinic (3.13%).

**Table 2:** Approval rates among approached patients based on setting of consent and demographic features (*N* = 460). Consent setting categories include pre-operative clinic visit, pre-operative waiting area, inpatient post-operative setting, and after discharge (either by mail or at the post-operative clinic visit). P-values were calculated using two-sided chi-square tests. Approval rates differed significantly by consent setting (presurgical setting vs. all other groups, p < 0.0001), age (<80 vs ≥80 years, p = 0.0084), race/ethnicity (White non-Hispanic vs all other groups, p = 0.0084), and suspected uterine cancer status (p = 0.0331), but not by rurality (p = 0.7452).

| **Setting of Consent for Approached Patients (*N*=460)** | **Approved (*N*=428)** | **Declined (*N*=32)** | **Approval Rate** |
|---|---|---|---|
| Prior to surgery (pre-operative clinic visit) | 35 (8.18%) | 1 (3.13%) | 97.22% |
| Prior to surgery (pre-operative waiting area) | 348 (81.30%) | 16 (50%) | 95.60% |
| After surgery (inpatient) | 22 (5.14%) | 4 (12.5%) | 84.62% |
| After discharge (post-operative clinic visit or by mail) | 23 (5.37%) | 11 (34.38%) | 67.65% |
| **Approached Patient Race/Ethnicity** |  |  |  |
| White, non-Hispanic | 408 (95.33%) | 27 (84.38%) | 93.80% |
| Hispanic or Latino of any race | 8 (1.87%) | 0 | 100% |
| African American or Black, non-Hispanic | 7 (1.64%) | 1 (3.13%) | 87.5% |
| Asian | 2 (0.47%) | 0 | 100% |
| American Indian or Alaskan Native | 0 | 2 (6.25%) | 0 |
| Native Hawaiian or Pacific Islander | 0 | 0 | 0 |
| 2+ more Races | 1 (0.23%) | 0 | 100% |
| Declined to answer | 2 (0.47%) | 2 (6.25%) | 50% |
| **Age of Consent for Approached Patients** |  |  |  |
| Under 40 | 21 (4.91%) | 1 (3.13%) | 95.45% |
| 40-59 | 119 (27.80%) | 12 (37.50%) | 90.84% |
| 60-79 | 268 (62.62%) | 14 (43.75%) | 95.03% |
| 80-90 | 20 (4.67%) | 5 (15.63%) | 80% |
| **RUCA Code - Approached Patients** |  |  |  |
| 1 through 3 (urban) | 255 (59.58%) | 20 (62.50%) | 92.73% |
| 4 through 10 (rural) | 173 (40.42%) | 12 (37.50%) | 93.51% |
| **Language - Approached Patients** |  |  |  |
| English | 427 (99.77%) | 32 (100%) | 93.03% |
| Korean | 1 (0.23%) | 0 | 100% |
| **Pre-operative Suspected Uterine Cancer** |  |  |  |
| Yes | 245 (57.2%) | 15 (46.9%) | 94.2% |
| No | 183 (42.8%) | 17 (53.1%) | 91.5% |

Consent rates were high across all age groups younger than 80 years (90.8-95.5%). In contrast, patients aged 80-90 years had a lower consent rate of 80.0%, and consent rates differed significantly between patients younger than 80 years and those aged 80 years or older (p = 0.0084). Consent rates also differed by race/ethnicity (p = 0.0084 White non-Hispanic vs. all other groups), although low sample sizes precluded statistical analyses of individual racial and ethnic minority groups. In contrast, consent rates were comparable between urban (92.7%) and rural (93.5%) patients (p = 0.7452).

We hypothesized that patients with a preoperative biopsy suggestive of cancer (e.g., prior uterine biopsy) may be more likely to consent for research as compared to those with a suspected ovarian malignancy. Consistent with this hypothesis, patients with a preoperative suspicion of uterine cancer demonstrated higher consent rates than patients without a suspected uterine malignancy (94.7% versus 89.1%, p = 0.0331). This difference may reflect greater familiarity with diagnostic procedures and tissue collection among patients undergoing evaluation for uterine cancer.

### Tumor collection outcomes

Tumor acquisition outcomes are detailed in **Table 3**. Of the 460 approached patients, tumor tissue was successfully obtained from 257 (55.87%) patients. Among collected samples, the majority were obtained from White, non-Hispanic patients (95.72%) and patients aged 60-79 years (67.32% of collected specimens), reflective of the patient population in the study cohort and the average age of diagnosis for uterine and ovarian cancers. Barriers to specimen availability included prioritization of tissue for diagnostic evaluation, insufficient residual tumor (e.g., less than our research protocols require), tissue is not available within standard staffing hours and lack of patient consent, particularly after discharge. These findings highlighted stages in the biobanking workflow that could be targeted in future quality improvement efforts to increase specimen availability.

Differences by race/ethnicity mirrored the overall demographic makeup of the cohort, with low representation of non-White groups in both collected and non-collected specimens. Among collected tumors, the majority were endometrial cancers. Specifically, low-grade (FIGO grades 1 and 2) endometrioid histology accounted for the largest proportion, with FIGO grade 1 endometrioid carcinoma being the most frequently collected.

**Table 3:**
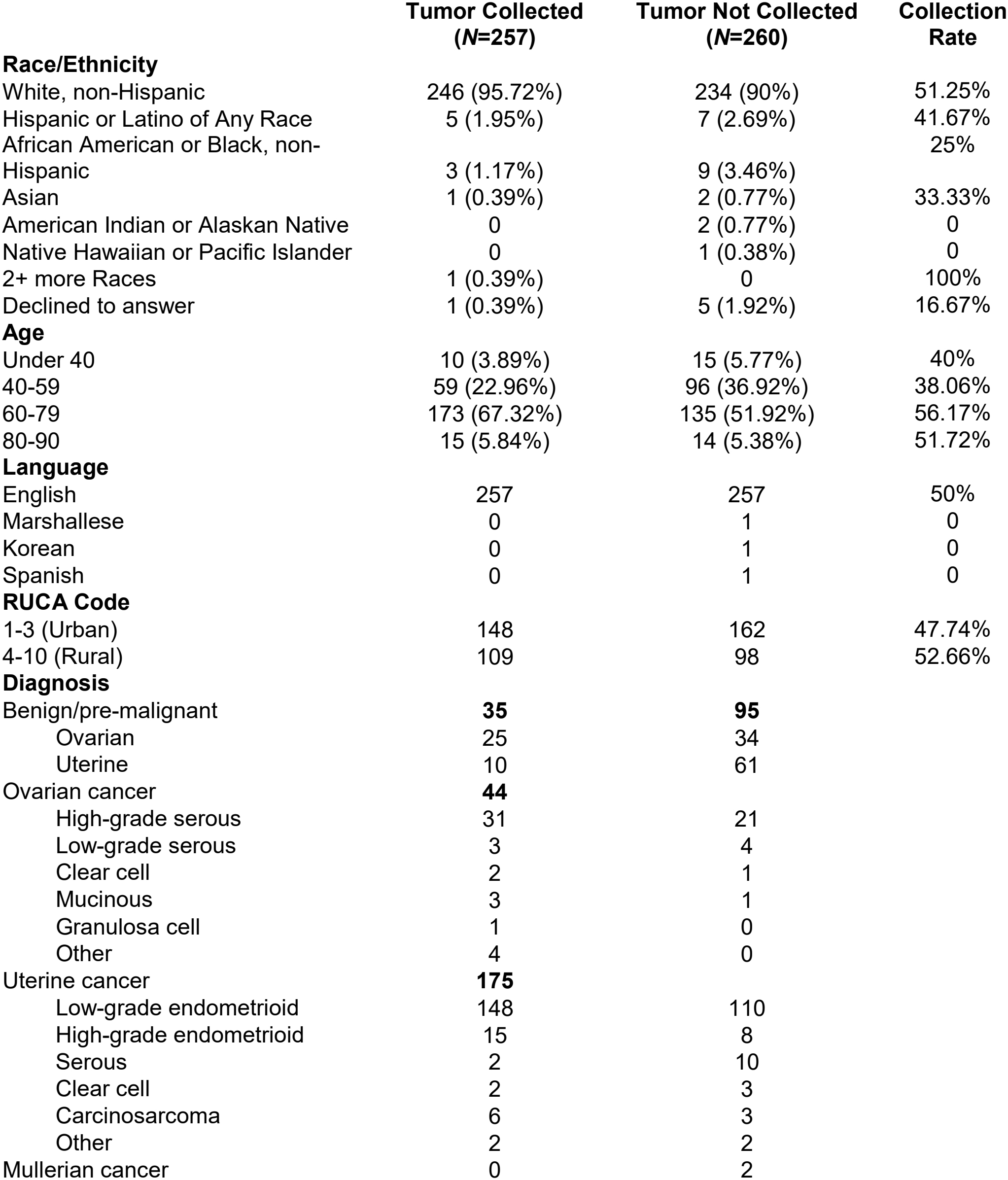
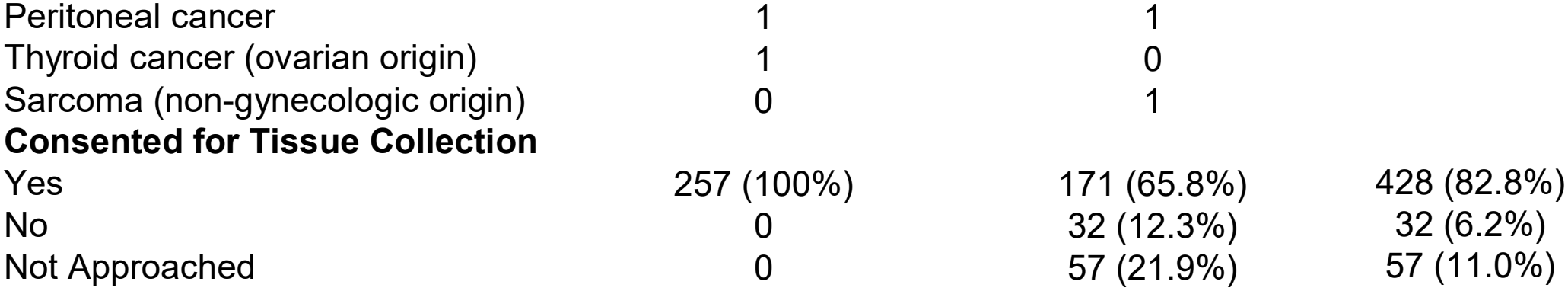
Success rate for tumor collection by demographics, diagnostic, and operational characteristics (*N* = 517). The patient population includes all patients that met pre-screening eligibility regardless of consent. Tumor collection status is broken into two groups of “collected” (*n* = 257), and “not collected” (*n* = 260).

|  | **Tumor Collected (*N*=257)** | **Tumor Not Collected (*N*=260)** | **Collection Rate** |
|---|---|---|---|
| **Race/Ethnicity** |  |  |  |
| White, non-Hispanic | 246 (95.72%) | 234 (90%) | 51.25% |
| Hispanic or Latino of Any Race | 5 (1.95%) | 7 (2.69%) | 41.67% |
| African American or Black, non-Hispanic | 3 (1.17%) | 9 (3.46%) | 25% |
| Asian | 1 (0.39%) | 2 (0.77%) | 33.33% |
| American Indian or Alaskan Native | 0 | 2 (0.77%) | 0 |
| Native Hawaiian or Pacific Islander | 0 | 1 (0.38%) | 0 |
| 2+ more Races | 1 (0.39%) | 0 | 100% |
| Declined to answer | 1 (0.39%) | 5 (1.92%) | 16.67% |
| **Age** |  |  |  |
| Under 40 | 10 (3.89%) | 15 (5.77%) | 40% |
| 40-59 | 59 (22.96%) | 96 (36.92%) | 38.06% |
| 60-79 | 173 (67.32%) | 135 (51.92%) | 56.17% |
| 80-90 | 15 (5.84%) | 14 (5.38%) | 51.72% |
| **Language** |  |  |  |
| English | 257 | 257 | 50% |
| Marshallese | 0 | 1 | 0 |
| Korean | 0 | 1 | 0 |
| Spanish | 0 | 1 | 0 |
| **RUCA Code** |  |  |  |
| 1-3 (Urban) | 148 | 162 | 47.74% |
| 4-10 (Rural) | 109 | 98 | 52.66% |
| **Diagnosis** |  |  |  |
| Benign/pre-malignant | **35** | **95** |  |
| Ovarian | 25 | 34 |  |
| Uterine | 10 | 61 |  |
| Ovarian cancer | **44** |  |  |
| High-grade serous | 31 | 21 |  |
| Low-grade serous | 3 | 4 |  |
| Clear cell | 2 | 1 |  |
| Mucinous | 3 | 1 |  |
| Granulosa cell | 1 | 0 |  |
| Other | 4 | 0 |  |
| Uterine cancer | **175** |  |  |
| Low-grade endometrioid | 148 | 110 |  |
| High-grade endometrioid | 15 | 8 |  |
| Serous | 2 | 10 |  |
| Clear cell | 2 | 3 |  |
| Carcinosarcoma | 6 | 3 |  |
| Other | 2 | 2 |  |
| Mullerian cancer | 0 | 2 |  |
| Peritoneal cancer | 1 | 1 |  |
| Thyroid cancer (ovarian origin) | 1 | 0 |  |
| Sarcoma (non-gynecologic origin) | 0 | 1 |  |
| **Consented for Tissue Collection** |  |  |  |
| Yes | 257 (100%) | 171 (65.8%) | 428 (82.8%) |
| No | 0 | 32 (12.3%) | 32 (6.2%) |
| Not Approached | 0 | 57 (21.9%) | 57 (11.0%) |

## Discussion

In this study, we evaluated patterns of patient consent and tumor collection in gynecologic oncology patients at a single comprehensive cancer center in the upper Midwest of the US. While overall consent rates were high at 93%, tumor acquisition was less successful, with specimens collected from only 57% consented patients. Consent was commonly obtained from patients’ preoperative rooms before surgery, whereas post-collection consent after discharge demonstrated the highest decline and non-return rates. Samples were destroyed if consent was not obtained within 90 days after surgery. Tumor collection was most successful in patients aged 60-79 years, while younger and rural patients had lower collection rates. These findings highlight both the strengths of current biobanking workflows as well as opportunities to improve specimen acquisition.

These findings provide a baseline assessment of consent and specimen acquisition workflows for future quality improvement efforts. The high consent rate among approached patients, together with the lower portion of patients contributing tumor specimens, indicates that patient willingness alone does not determine biospecimen availability. Separate monitoring of approach rates, consent outcomes, and specimen acquisition may help to identify clinical and operational constraints that limit research access to tissue; this monitoring can then guide targeted process improvements.

High consent rates are consistent with previous reports that most patients are willing to participate in biobanking when asked ^18^. Prior studies have noted that patients value contributing to future cancer research and view specimen donation as a low-burden opportunity to help others ^19^. Our study reinforces this idea, showing strong agreement across most demographic groups. However, the setting of consent strongly influenced outcomes. The pre-surgery waiting area setting, which is a private setting, yielded the majority of approvals but may limit patient engagement due to time constraints, while consenting after discharge, designed to maximize inclusion, had the lowest success. This dichotomy between accessibility and timing echoes challenges documented at other academic centers^20^.

Representation in biobanking remains a pressing concern. Nationally, non-White, rural, and non-English-speaking populations are underrepresented in cancer research, with accompanying worse clinical outcomes ^15^. Our cohort reflects similar patterns, with the vast majority of specimens collected from White, English-speaking patients. A notable strength of this cohort was the inclusion of a large rural patient population, with 40.04% of approached patients residing in rural communities. We found that rural and urban patients consented at comparable rates. However, rural participants were less likely to have specimens collected, potentially due to logistical barriers related to accessing surgical care. These barriers include factors that may influence procedure timing and specimen procurement ^21^. For example, patients who must travel a longer distance are often scheduled for later in the day, and one barrier to specimen collection is when the procedure extends past 5 pm (*n* = 9). These findings align with work showing that rural residence is associated with reduced access to research participation^22^ and identify after-hours staffing as a potential opportunity to increase specimen procurement in underrepresented populations.

Our cohort was drawn from the clinic population; however, representativeness of the overall clinic population was not formally assessed, and the statewide comparison evaluated how the cohort differed from Iowa’s adult population. Of the 517 prescreened patients, 92.8% were White, non-Hispanic, compared with 83.3% of Iowa adults. Only 2.3% of our cohort identified as Hispanic/Latino, whereas Hispanic/Latino individuals represent 5.8% of the state population. Asian patients represented 0.6% of our study population compared with 2.3% statewide, and American Indian/Alaskan Native patients accounted for 0.4% statewide and in our group. Only 0.2% of our cohort identified as Native Hawaiian or Pacific Islander compared with 0.1% statewide, and 0.2% reported two or more races compared with 5.1% statewide. This divergence indicates that while Iowa is predominantly White/non-Hispanic, minority populations are still underrepresented in biobank participants relative to their state-level proportions, particularly Hispanic/Latino, Asian, and multiracial individuals. These gaps suggest that underrepresentation in our study is not solely attributable to state demographics but may also reflect barriers to participation such as language differences, reduced engagement with medical centers, and systemic challenges influencing both consent opportunities and tumor collection ^15^. Underrepresentation of certain demographic groups may limit the ability of biobanks to capture the full spectrum of disease characteristics and treatment responses across patient populations.

Lack of specimen collection in our study was largely due to clinical pathology prioritization for primary diagnosis and insufficient tumor volume, consistent with prior reports from gynecologic and other cancer biobanks^16, 23^. These barriers reflect the complex interface between clinical care and research, where diagnostic needs appropriately take precedence and operational factors, such as procedures occurring outside tissue procurement staffing hours, may further limit specimen acquisition. Lack of tissue procurement was both because the procedure occurred after standard business hours, which impeded both consenting and tissue procurement. Consenting after surgery further introduced attrition, as tissue was discarded if consent was not returned within the three-month holding period. Together, these findings demonstrate that optimizing collaboration between surgical pathology and research teams, expanding specimen collection capacity, and developing more flexible consent pathways may reduce specimen loss and improve biobank representativeness.

This study has several limitations. First, it reflects the experience of a single institution in the upper Midwest region of the U.S., and results may not be generalizable to other regions of the U.S. or countries with different patient populations. Second, the demographic makeup of the State of Iowa contributed to limited representation of certain groups, restricting subgroup comparisons. Third, while reasons for non-collection were documented, qualitative data on patient decision-making and barriers to returning consent documents received by mail were not available. Finally, this analysis evaluated consent and procurement outcomes but did not assess biospecimen integrity or the effectiveness of workflow interventions. Despite these limitations, this study contributes to the literature by examining both patient consent and tissue procurement within a gynecologic cancer biobank, including variation in consent across clinical settings and patient characteristics and documented reasons for non-collection. By evaluating these distinct stages, this analysis highlights barriers that persist beyond patient willingness to participate and provides a baseline to inform future quality improvement efforts in consent and procurement workflows.

## Conclusions

In our study of gynecologic cancer biobanking at an academic medical center, we observed high patient consent rates across multiple clinical settings. Despite this strong willingness to participate in research, we obtained biospecimens from fewer than half of prescreened patients. Much of this attrition was driven by factors outside of patient willingness, including prioritization of tissue for diagnostic pathology, insufficient residual material, and non-response to post-collection consent requests.

These findings highlight a gap between high patient willingness to participate in research and successful specimen acquisition, with operational and logistical barriers limiting specimen availability. Improving workflow coordination and consent processes may help address this gap while maintaining informed consent and promoting participation across all gynecologic cancer patients. While the rate of pre-operative consenting was high, potential strategies to further improve it include offering electronic consent during the day-of-surgery admission process or providing consent materials by mail or at a preoperative visit for patients to review and return on the day of surgery. Providing materials in advance could give patients more time to consider participation before the heightened emotions and competing demands of the surgical day.

Future quality improvement efforts could use these current findings to help assess periodic review of reasons for lack of tissue collection, tracking of pending post-collection consent with designated follow-up plans, and assessment of coordination between surgical pathology and tissue procurement teams. Such monitoring could help disentangle clinically necessary limits on tissue availability from potentially modifiable workflow barriers, while preserving diagnostic priorities and voluntary informed consent. Similar infrastructure investments, including universal prescreening and standardized communication with clinical teams, have been successfully implemented by other gynecologic oncology tissue banks ^24^. Improved coordination between pathology services and research procurement teams, along with expanded collaboration across biobanking networks, has the potential to significantly increase the availability of biospecimen for research across all patients.

## Data Availability

All data produced in the present work are contained in the manuscript.

## DECLARATIONS

### Ethics approval and consent to participate

The study was conducted in accordance with the Declaration of Helsinki and approved by the Institutional Review Board of University of Iowa (IRB protocols #201708847-PERCH Unified Biorepository Consent, approved on 25 June 2023 and #201809807 – GynOnc Bank protocol, approved on 5 January 2022).

### Consent for publication

Not applicable

### Availability of data and materials

All data and materials generated during this study are included in this published article and its supplementary information files are available from the corresponding author on reasonable request.

## Acknowledgements

We gratefully acknowledge the support of the Tissue Procurement Core at The University of Iowa, and Alexa Ciero from the U.S. Census Bureau for assistance with State of Iowa demographic information.

